# Opposing modulation of top-down attention control by oromucosal oxytocin and atosiban in an antisaccade task

**DOI:** 10.64898/2026.12.23.26371395

**Authors:** Yan Zhang, Huan Liu, Yige Wang, Pan Li, Lun Luo, Ke Yang, Keith M. Kendrick

## Abstract

The balance between top-down and bottom-up attention is altered in a number of psychiatric disorders and this has led to studies focusing on pharmacological interventions which can influence this balance. Accumulating evidence suggests that exogenous administration of the neuropeptide oxytocin can influence both top-down and bottom-up attention, particularly for social stimuli, but it is unclear whether its effects are influenced by dose, task demands or peripheral or central receptors. The present study employed a randomized, double-blind, placebo-controlled design, investigating the effects of oromucosally administered oxytocin and its receptor antagonist atosiban, to primarily target peripheral receptors, on distinct attentional components, using a demanding version of the established anti-saccade paradigm featuring emotional faces. Results revealed that, compared with the placebo group, both the 24 IU and 48 IU doses of oxytocin increased plasma concentrations; however, only the 48 IU dose increased prosaccade latencies and decreased antisaccade errors as well as the ratio between them. Atosiban produced the opposite effect and did not change oxytocin concentrations. These findings suggest when task demands on top-down attention are high, exogenous oxytocin acting on peripheral receptors primarily enhances top-down attention and reduces interference from bottom-up attention. Furthermore, blockade of peripheral oxytocin receptor responses to endogenous oxytocin reduces top-down attention in this context. Possibly the modulatory effects of oxytocin on attention may be exerted via peripheral receptor modulation of vagal projections to the brain.

## Introduction

Attention plays a fundamental role in human cognition by allowing us to orient towards, process and respond to stimuli which are important in our environment while ignoring irrelevant ones (Calahan and Terry, 2015). Top-down attention involves voluntary, goal-directed control and is relatively slow, whereas bottom-up attention is involuntary, fast, and driven by physical salience (Theeuwes, 2018). While the dorsal and ventral attention networks were originally considered to control top-down and bottom-up attention respectively, it now appears there is a degree of overlap between the neural circuits involved, although they may differ in terms of the responses of individual neurons in these regions (Banerjee et al., 2017). The balance of bottom-up and top-down mechanisms is important for normal functioning, but is disturbed in many psychiatric (Ekin et al., 2024; LeDuke et al., 2023; Kim et al., 2021; Neumann et al., 2006; Ursino et al., 2022) and neurodegenerative (Waldthaler et al., 2022) disorders, as well as during normal ageing (ElShafei et al., 2022).

The neuropeptide oxytocin (OT) alters functional connectivity in both dorsal and ventral attention networks (Jiang et al., 2021; Xin et al., 2021) and may influence attention through its modulatory actions on noradrenaline and dopamine (see Yao and Kendrick, 2025), which are known to play important roles in attention (Del Campo et al., 2011). Intranasal or oromucosal administered OT have been reported to increase attention towards social stimuli no matter whether they are the only object of attention or distractors (Xu et al., 2019; Xu et al., 2022; Zhuang et al., 2022; Yao and Kendrick 2025; Zhou et al., 2026; Zhang et al., 2026). This tends to emphasize OT’s potential role in facilitating bottom-up attention and has led to an influential hypothesis that OT enhances the salience of important cues in the environment, particularly social ones (Shamay-Tsoory and Abu-Akel, 2016). Given evidence for weakened top-down attentional control in many psychiatric and neurodegenerative disorders, this would indicate that OT treatment might actually make things worse rather than better. However, some studies have also reported evidence that OT can modulate top-down attention (Xu et al., 2015; Zhou et al., 2026) and facilitate learning from errors in an associative learning task (Zhou et al., 2024). It is therefore unclear whether OT mainly influences bottom-up or top-down mechanisms or both. While previous studies have focused on OT’s effects on the competition between top-down and bottom-up attention using a number of different tasks (see Yao and Kendrick, 2025), they have not addressed whether it may act to optimize the balance between them, although one study has reported EEG evidence that OT appears to improve this balance in adolescent autistic individuals (Korisky et al., 2022).

The antisaccade (AS) task is a behavioral paradigm assessing response inhibition with eye-tracking measures often used in attention research and where subjects are instructed either to make their first saccade either towards (prosaccade, PS) or away from (antisaccade, AS) a specific stimulus (Hutton and Ettinger, 2006). Typically, studies focus separately on PS errors and latencies as indices of bottom-up attention, and AS errors and latencies as indices of top-down attention. Performance on these tasks is influenced by task context, such as instructions, procedure and stimulus properties (e.g., content, positions and luminance (Taylor & Hutton, 2007; Taylor & Hutton, 2009; Aponte et al., 2018). The neural correlates for both AS and PS performance also overlap with those controlling top-down and bottom-up attention (Ettinger et al., 2008; Coe and Munoz, 2017), and are influenced by cholinergic, dopaminergic and noradrenergic transmission (Reilly et al., 2008; Aponte et al., 2020; Orlando et al., 2024). There is extensive evidence for altered performance in this task in both psychiatric (Hutton and Ettinger, 2006; Reilly et al., 2013; Bey et al., 2018; Maron et al., 2021; Si et al., 2022; LeDuke et al., 2023; Lockwood Estrin et al., 2024; Ekin et al., 2024) and neurodegenerative disorders (Waldthaler et al., 2022; Orlando et al., 2024), primarily in terms of increased AS errors reflecting problems with top-down inhibitory control. There is also an inverse relationship between PS latency on correct trials and AS error rate (Taylor & Hutton, 2007; Taylor & Hutton, 2009; Crawford et al., 2011; Schaeffer et al., 2015). This has led to a competitive computational model providing an index of top-down relative to bottom-up attention (Cutsuridis, et al., 2014; Cutsuridis, 2015; Cutsuridis, 2017; Cutsuridis, et al., 2021), whuch can also be considered to reflect the balance between bottom-up and top-down attention. However, to date no studies have investigated whether this measure can be influenced by pharmacological or other interventions. Additionally, the extent to which subjects make repeated errors may be an important index of learning in this task.

In our previous studies reporting the effects of OT in the AS task (Xu et al., 2019; Xu et al., 2022; Zhuang et al., 2022), error rates towards social stimuli were actually quite low (PS: 1-3%; AS: 12-15%) and latencies short (PS:165-206 ms; AS: 258-283 ms), suggesting that the task paradigm was considered relatively easy allowing a greater influence of bottom-up attention. This may reflect the extent to which social stimuli in tasks can act as distractors with OT tending to facilitate attention more towards social stimuli when task demands requiring voluntary attention to other cues are not that high. In the current study we therefore made the task more difficult by decreasing the stimulus duration from 1000 ms to 800 ms (with corresponding jittered inter-stimulus intervals of 1.8–4.3 s) and increased fatigue through shorter rest breaks between blocks (inter-block rest time fixed at 10 seconds). There is also increasing evidence that exogenously administered OT influences behavior by acting on its peripheral receptors, possibly via the vagus nerve (see Yao and Kendrick, 2025; Zhang et al., 2026) and so we employed an oromucosal administration route for both OT and its receptor antagonist atosiban (alone or prior to 24IU OT), to primarily target peripheral OT receptors. OT may also have dose-dependent effects on social cognitive functions (Quintana et al., 2017; Chen et al., 2021) and we therefore investigated effects of two different doses of OT (24IU and 48IU) on performance in this more demanding AS task.

We hypothesized that, with a more demanding AS task, OT would dose-dependently influence the balance between bottom-up and top-down control by weakening impulsive responses (measured by PS) and conversely strengthening top-down control by reducing AS errors, repeated errors, and the ratio between AS errors and PS latencies. We also hypothesized that atosiban would have the opposite effects to OT and block the effects of oromucosal OT and that changes in OT concentrations would be associated with task performance.

## Experimental Procedures

### Study procedure and participants

This was a randomized, double-blind, placebo (PLC)-controlled study with 5 treatment groups (see Figure 1 for details). An a priori power analysis conducted using G*Power for a two-way mixed ANOVA indicated a total sample size of 250 was sufficient to achieve 80% statistical power (*f* = 0.28, □= 0.05) and we therefore enrolled 250 adult male participants in total, with 50 individuals per group. Given that all experimental groups received two treatments (separated by a 15-minute interval), with two groups receiving atosiban as the first treatment and the other three groups receiving PLC as the first treatment, the five treatment groups were as follows: PLC + PLC, PLC + 24IU OT (4IU per spray), PLC + 48IU OT (8IU per spray), 150μg atosiban + PLC, and 150μg atosiban + 24IU OT. The 150μg atosiban dose (25μg per spray) was chosen based on our previous study (Zhang et al., 2026). See supplementary material 1 for detailed composition of treatment sprays. The AS task started 30 min after the second treatment spray. We chose to give atosiban only prior to 24IU OT both to avoid increasing group numbers and because we anticipated that, as a competitive antagonist, atosiban would be more likely to have effects in competition with a lower dose of OT. Within-group binomial tests and between-group Fisher’s exact test showed that the correct identification rates for both sprays across all five independent groups did not significantly exceed the chance level of 1/9 (derived from two independent three-choice guesses, with options placebo, OT, or atosiban each time, i.e.,1/3 × 1/3 = 1/9) and did not differ among groups (Fisher–Freeman–Halton exact test, χ^2^ = 3.409, *p* = 0.445), confirming successful blinding. To control for potential group differences in psychological traits, all the participants completed Chinese versions of State-Trait Anxiety Inventory (STAI) (Barnes et al., 2002), Liebowitz social anxiety scale (LSAS) (Liebowitz, 1987), Beck’s depression inventory-□ (BDI-□) (Beck et al., 1996), Autism Spectrum Quotient (AQ) (Baron-Cohen et al., 2001), and Behavioral Activation and Inhibition Scale (BIS/BAS) (Carver and White, 1994). To assess the effect of treatments and task completion on stress and mood, they also completed the Positive and Negative Affect Schedule (PANAS-Watson et al., 1988) and state-STAI questionnaires before and after the experiment. Blood samples (5ml) were taken before the first treatment (T1: 0 min) and then prior to the second treatment (T2: +15 min) and 30 min after the second treatment (T3: +45 min). During the post-treatment waiting periods, participants were asked to rest and not use mobile phones. All the participants were required to avoid caffeine and alcohol for 24 hours and fast for 2 hours before the study. Exclusion criteria included self-reported: □) past or current diagnosis of neurological or psychiatric disorders; □□) use of psychotropic medications. Twenty-seven participants were excluded due to problems performing the task (error rates or latencies > ± 3 SD, n = 17; incomplete data, n = 10), leaving 223 subjects in the final analysis (PLC + PLC: 45, PLC + 24IU OT: 46, PLC + 48IU OT: 46, atosiban + PLC: 43, atosiban + 24IU OT: 43).

**Figure 1.**
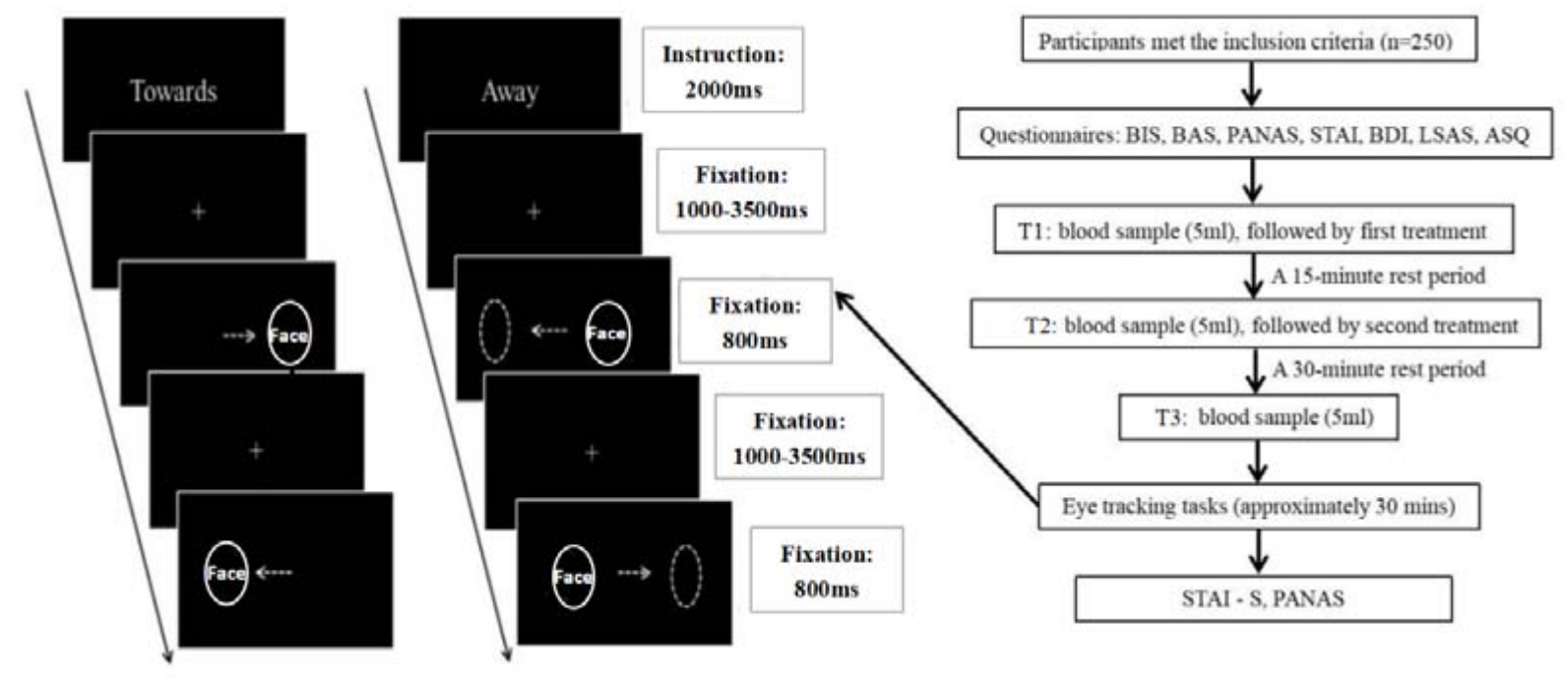
Experimental Procedure

Approval for the experiment was obtained from the Ethics Committee of the University of Electronic Science and Technology of China. The trial was pre-registered as a clinical study (NCT07140237). Each participant signed a written informed consent form after receiving a detailed explanation of the procedures.

### Biological samples

Blood samples (6ml) were drawn via a temporary indwelling catheter in the median cubital vein and centrifuged to collect plasma. Samples were then kept at -80 deg C until assays were performed. Plasma OT concentrations (1.2 ml) were measured in duplicate using an ELISA (Enzo Life Science, Farmingdale, NY, USA, Catalog #: ADI-901-153A, RRID: AB_2815012) after 4-fold concentration and extraction (Kou et al., 2021; Chen et al., 2022; Xu et al., 2022; Yao et al., 2023; Zhang et al., 2026]. Sensitivity was 2 pg/ml with inter- and intra-coefficients of variation of < 10%.

### Antisaccade paradigm

Consistent with our previous studies using static emotional face stimuli, 6 PS and 6 AS random blocks were presented with 40 trials in each block. In each block facial stimuli with five emotional conditions (happy, fearful, angry, sad, neutral – 8 per block) were presented randomly on the screen. Participants were instructed to finish the tasks both quickly and accurately. Before the primary task, they practiced one PS and one AS block using circles as stimuli. To increase task difficulty relative to our previous studies, in which the inter-block rest time was self-paced by participants, the rest period was fixed at 10 seconds which approximately halved the total period of the task and stimulus duration decreased from 1000ms to 800ms to reduce the intervals between successive stimuli (i.e. with the jitter inter-stimulus onset intervals were 1.8 – 4.3 s). Eye movement data were captured using an EyeLink 1000 Plus system (SR Research, Ottawa, ON, Canada) operating in monocular mode, with a sampling rate of 2,000 Hz and a screen resolution of 1,024 × 768. A chin rest was used to fix the standard distance between subjects’ eyes and the screen at 57 cm, and a nine-point calibration was conducted prior to the paradigm.

### Indicators for attention control

Attention control ability was indexed by error rate and latency in PS and AS (PS error rate and latency for bottom-up control and AS error rate and latency for top-down control). Additionally, the number of repeated errors was used as an index of error-based learning. Finally, based on the negative correlations between PS latency and AS error (Crawford et al., 2011; Taylor & Hutton, 2007; Taylor & Hutton, 2009; Schaeffer et al., 2015), ratios of AS error rate to PS latency was used as an index of the balance between top-down and bottom-up control (a greater ratio indicates weaker top-down relative to bottom-up control).

### Statistical analysis

Raw eye movement data were exported and preprocessed using EyeLink Data Viewer 3.1. Trials with latencies < 70 or > 700 ms and saccade velocity < 30°/s were deleted (Xu et al., 2019; Xu et al., 2022; Zhuang et al., 2022). An error was defined as the first saccade made in the opposite direction to the one required; the latency was measured only for correct trials. Statistical analyses were performed using SPSS 25.0 (SPSS Inc., Chicago, IL, USA). An independent-samples t-test was used to examine the difference in task difficulty between the current study and previous studies. One-way analysis of variance (ANOVA) was adopted to compare group differences in age and questionnaire scores completed before experiment. For within-subject factors, Mauchly’s tests indicated that the sphericity assumption was met (all *ps* > 0.05); mixed-design ANOVAs were performed to examine the scores of PANAS and state-STAI, behavioral data, and plasma OT concentrations. The homogeneity of variance across groups was examined using Levene’s test based on medians (the Brown–Forsythe test). The results indicated that the assumption of homogeneity of variance was met for all groups (*p* > 0.05); accordingly, Tukey’s HSD test was employed for post hoc multiple comparisons. Pearson correlation analyses were used to examine the associations between absolute changes in OT concentration at T3 and attention control indicators. Bootstrap resampling with 2000 iterations was conducted to enhance results reliability.

## Results

### Demographics and questionnaire scores

One-way ANOVA revealed no significant group differences in age, AQ, STAI-T, BDI, LSAS, BIS, or BAS scores (all *p* > 0.05). A two-way mixed ANOVA showed no significant group or group × time interaction effects on state-STAI and PANAS scores (all *ps* > 0.05), but a significant main effect of time (all *ps* < 0.05). Post hoc tests indicated lower scores after the experiment than before it across groups.

### Task difficulty compared to previous studies

Compared with the combined PLC groups in our previous studies (Xu X et al., 2019; Xu D et al., 2022; Zhuang et al., 2022), t-tests revealed significantly higher PS and AS error rates in the current study (mean PS error rate = 3.33% vs 1.96%, *t* = 2.990, *p* = 0.003; AS error rate = 19.64% vs 13.57%, *t* = 3.235, *p* = 0.002) and longer latencies (mean PS latency = 212.34 vs 173.94 ms, *t* = 11.256, *p* < 0.001; AS latency 304.04 vs 235.16ms, *t* = 8.085, *p* < 0.001) in the PLC + PLC group, confirming that our changes to the paradigm had made the tasks more difficult as predicted.

### Comparisons of error rates across groups

A two-way mixed ANOVA revealed significant main effects of group (*F*_(4,218)_ = 5.984, *p* < 0.001, □_*p*_^*2*^ = 0.099), task (*F*_(1,218)_ = 455.480, *p* < 0.001, □_*p*_^*2*^ = 0.676) and an interaction effect of group × task (*F*_(4,218)_ = 3.637, *p* < 0.001, □_*p*_^*2*^ = 0.086). Post hoc tests for the main effect of group showed no significant differences between the PLC +PLC, PLC+ 24IU OT and PLC + 48IU OT groups, but these three groups had significantly lower error rates than the atosiban + PLC and atosiban + 24IU OT groups (all *ps* < 0.05), and the main effect of task showed that the AS error rate was significantly higher than for PS (*p* < 0.001). Post hoc tests for the interaction effect showed there was no significant effect of group in the PS task (*F*_(4,218)_ = 0.885, *p* = 0.474, □ _*p*_^*2*^ = 0.016), but significant group differences in the AS task (*F*_(4,218)_ = 6.263, *p* < 0.001, □ _*p*_^*2*^ = 0.086). Tukey’s HSD post hoc test showed that the PLC + 48IU OT group had significantly lower error rate than any other group (vs. PLC + PLC: *p* = 0.018, Cohen’*d* = 0.390; vs. PLC + 24IU OT : *p* = 0.0497, *d* = 0.377; vs. atosiban + PLC: *p* < 0.001, *d* = 0.868; vs. atosiban + 24IU OT: *p* < 0.001, *d* = 0.829); the error rate in the PLC + PLC group was significantly higher than in the atosiban + PLC (*p* = 0.012, *d* = 0.478) and atosiban + 24IU OT group (*p* = 0.042, *d* = 0.439); the PLC + 24IU OT group had significantly higher error rate than the atosiban + PLC (*p* = 0.020, *d* = 0.491), with a marginal difference relative to the atosiban + 24 IU OT group (*p* = 0.055, *d* = 0.453). See Figure 2 for details.

**Figure 2.**
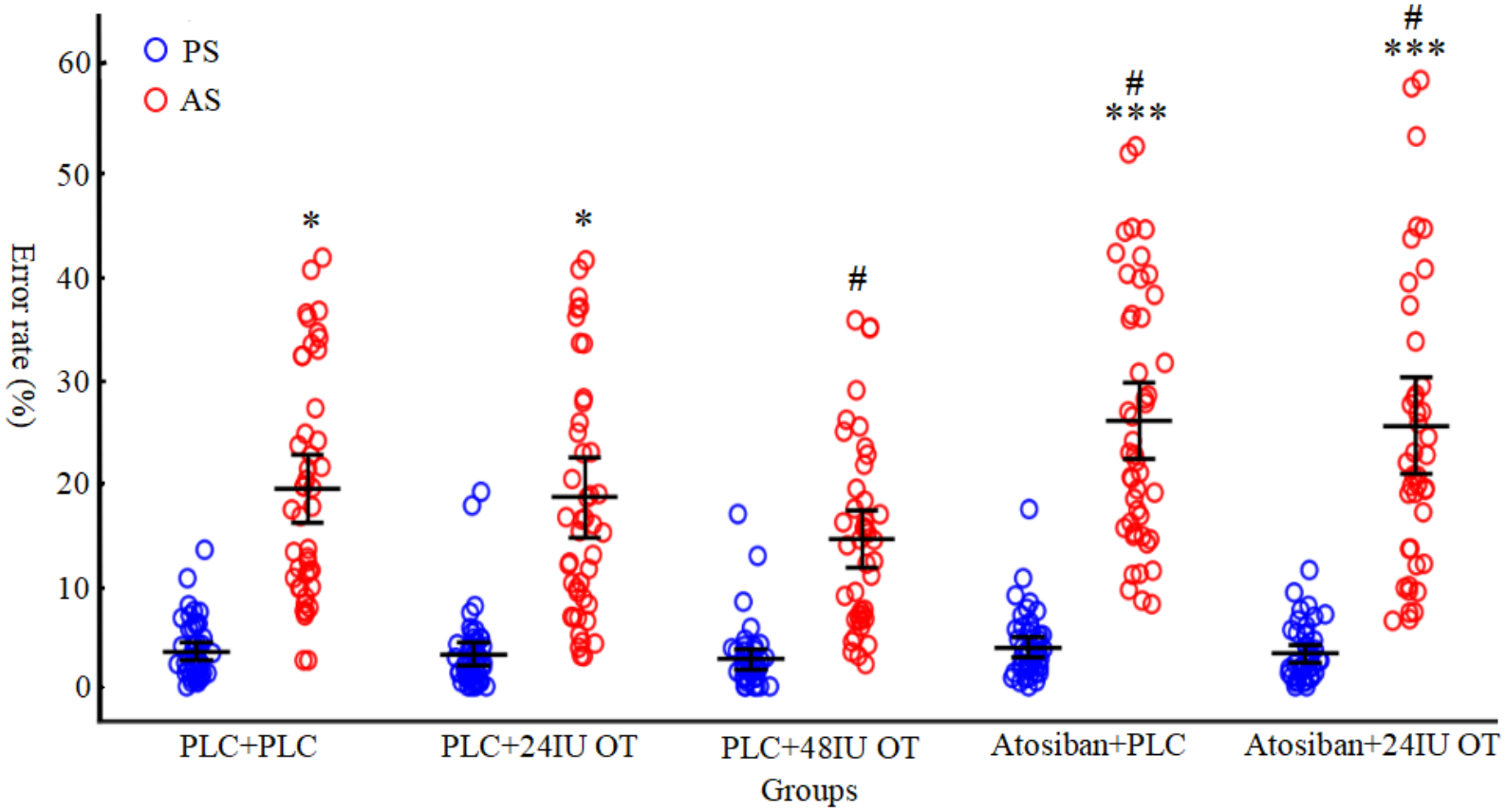
Treatment effects on error rates in prosaccade (PS) and antisaccade (AS) tasks across groups. \**p* < 0.05, *** *p* < 0.001 compared to the same task in the PLC + 48IU OT group. **#** *p* < 0.05 compared to the same task in the PLC + PLC group. Bars indicate means and 95% confidence intervals.

When face emotional valence (happy, fear, angry, sad, and neutral) was included as an independent variable, a three-way mixed ANOVA revealed no significant treatment effects on valence (*F*_(4,872)_ = 1.885, *p* = 0.111, □_*p*_^*2*^ = 0.009), group × valence (*F*_(16,872)_ = 0.924, *p* = 0.541, □_*p*_^*2*^ = 0.017), valence × task (*F*_(4,872)_ = 2.077, *p* = 0.082, □_*p*_^*2*^ = 0.009) or group × valence × task (*F*_(16,872)_ = 0.508, *p* = 0.944, □ _*p*_^*2*^ = 0.009). Significant effects were found for group (*F*_(4,218)_ = 6.025, *p* < 0.001, □ _*p*_^*2*^ = 0.100), task (*F*_(1,218)_ = 459.776, *p* < 0.001, □_*p*_^*2*^ = 0.678), group × task (*F*_(4,218)_ = 5.324, *p* < 0.001, □_*p*_^*2*^ = 0.089). Post hoc tests results matched the two-way mixed ANOVA, indicating that treatment effect on error rate was not significantly modulated by emotional valence.

### Comparisons of latencies across groups

A two-way mixed ANOVA revealed no main effect of group (*F*_(4,218)_ = 0.378, *p* = 0.824, □_*p*_ ^*2*^ = 0.007) but a significant main effect of task (*F*_(1,218)_ = 2734.244, *p* < 0.001, □_*p*_^*2*^ = 0.926) and a significant group × task interaction (*F*_(4,218)_ = 2.627, *p* = 0.036, □ _*p*_^*2*^ = 0.046). Post hoc tests for the main effect of task showed that the PS latency was significantly shorter than AS latency (*p* < 0.001). For the interaction effect, no significant group difference were observed in the AS task (*F*_(4,218)_ = 0.284, *p* = 0.888, □_*p*_^*2*^ = 0.005), but they was in the PS task (*F*_(4,218)_ = 2.695, *p* = 0.032, □_*p*_ ^*2*^ = 0.047). Post hoc tests (Tukey’s HSD) showed that the PLC + 48IU OT group had a significantly longer PS latency than any other group (vs. PLC + PLC: *p* = 0.031, Cohen’*d* = 0.430; vs. PLC + 24IU OT: *p* = 0.041, *d* = 0.438; vs. atosiban + PLC: *p* = 0.005, *d* = 0.588; vs. atosiban + 24IU OT: *p* = 0.002, *d* = 0.610); there were no significant differences between the PLC + PLC, PLC + 24IU OT, atosiban + PLC and atosiban + 24IU OT groups (all *p*s > 0.05). See Figure 3 for details.

**Figure 3.**
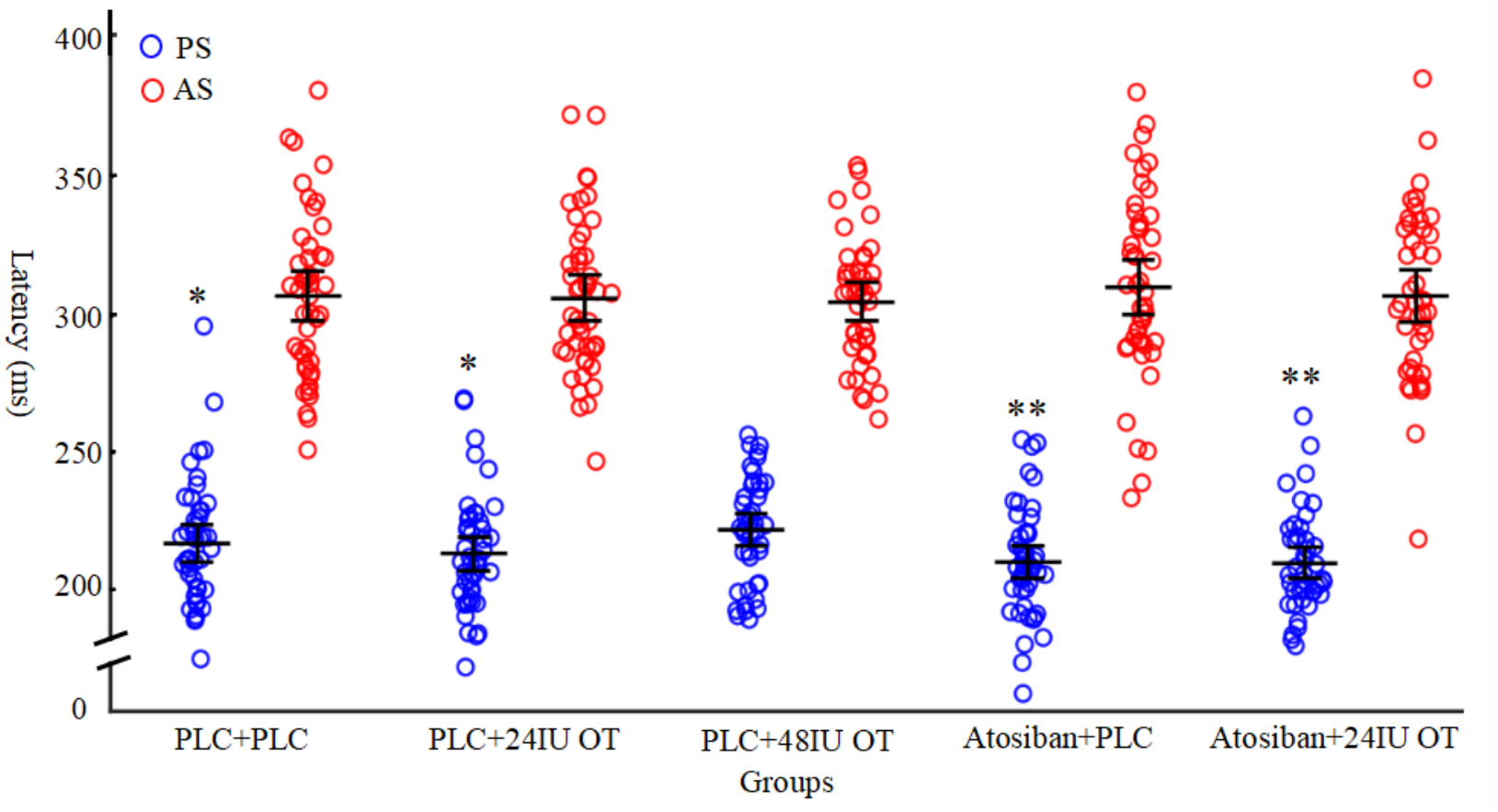
Treatment effect on latencies in prosaccade (PS) and antisaccade (AS) tasks across groups. \**p* < 0.05, ** *p* < 0.01 compared to the same task in the PLC + 48IU OT group. Bars indicate means and 95% confidence intervals.

When face emotional valence (happy, fear, angry, sad, and neutral) was included, a three-way mixed ANOVA revealed that no significant effects of group (*F*_(4,218)_ = 0.355, *p* = 0.840, □ _*p*_^*2*^ = 0.006), group × valence (*F*_(16,872)_ = 1.347, *p* = 0.161, □ _*p*_^*2*^ = 0.024), valence × task (*F*_(4,872)_ = 1.562, *p* = 0.182, □_*p*_^*2*^ = 0.007) or group × valence × task (*F*_(16,872)_ = 0.513, *p* = 0.942, □_*p*_^*2*^ = 0.009), but significant effects were found for valence (*F*_(4,872)_ = 2.895, *p* = 0.021, □_*p*_^*2*^ = 0.013), task (*F*_(1,218)_ = 2692.920, *p* < 0.001, □_*p*_^*2*^ = 0.925) and group × task interaction (*F*_(4,218)_ = 2.697, *p* = 0.032, □ _*p*_^*2*^ = 0.047), with post hoc test results matching the two-way mixed ANOVA, indicating the treatment effect on latency was not significantly modulated by emotional valence.

### Comparisons of repeated errors across groups

A two-way mixed ANOVA revealed main effects of group (*F*_(4,218)_= 3.696, *p* = 0.006, □_*p*_^*2*^ = 0.064) and task (*F*_(1,218)_ = 133.228, *p* < 0.001, □ _*p*_^*2*^ = 0.379), and an interaction effect of group × task (*F*_(4,218)_= 3.328, *p* = 0.011, □ _*p*_^*2*^ = 0.058). Post hoc tests for the main effect of group showed that the PLC + 48IU OT group had fewer repeated errors than atosiban + PLC and atosiban + 24IU OT groups (*ps* < 0.05). Post hoc tests for the main effect of task showed that repeated errors were significantly higher in AS than in PS (*p* < 0.001). For the interaction effect, only significant group differences were found in the AS task (*F*_(4,218)_ = 4.103, *p* < 0.003, □_*p*_^*2*^ = 0.070). Post hoc tests (Tukey’s HSD) showed that the PLC+ 48IU OT group had fewer repeated errors than any other group (vs. PLC + PLC: *p* = 0.031, Cohen’*d* = 0.307; vs. PLC + 24IU OT: *p* = 0.044, *d* = 0.356; vs. atosiban + PLC: *p* < 0.001, *d* = 0.634; vs. atosiban + 24IU OT: *p* < 0.001, *d* = 0.750); PLC + PLC group had significantly fewer repeated errors than atosiban + PLC (*p* = 0.046, *d* = 0.346) and atosiban + 24IU OT group (*p* = 0.0498, *d* = 0.443). See Figure 4 for details.

**Figure 4.**
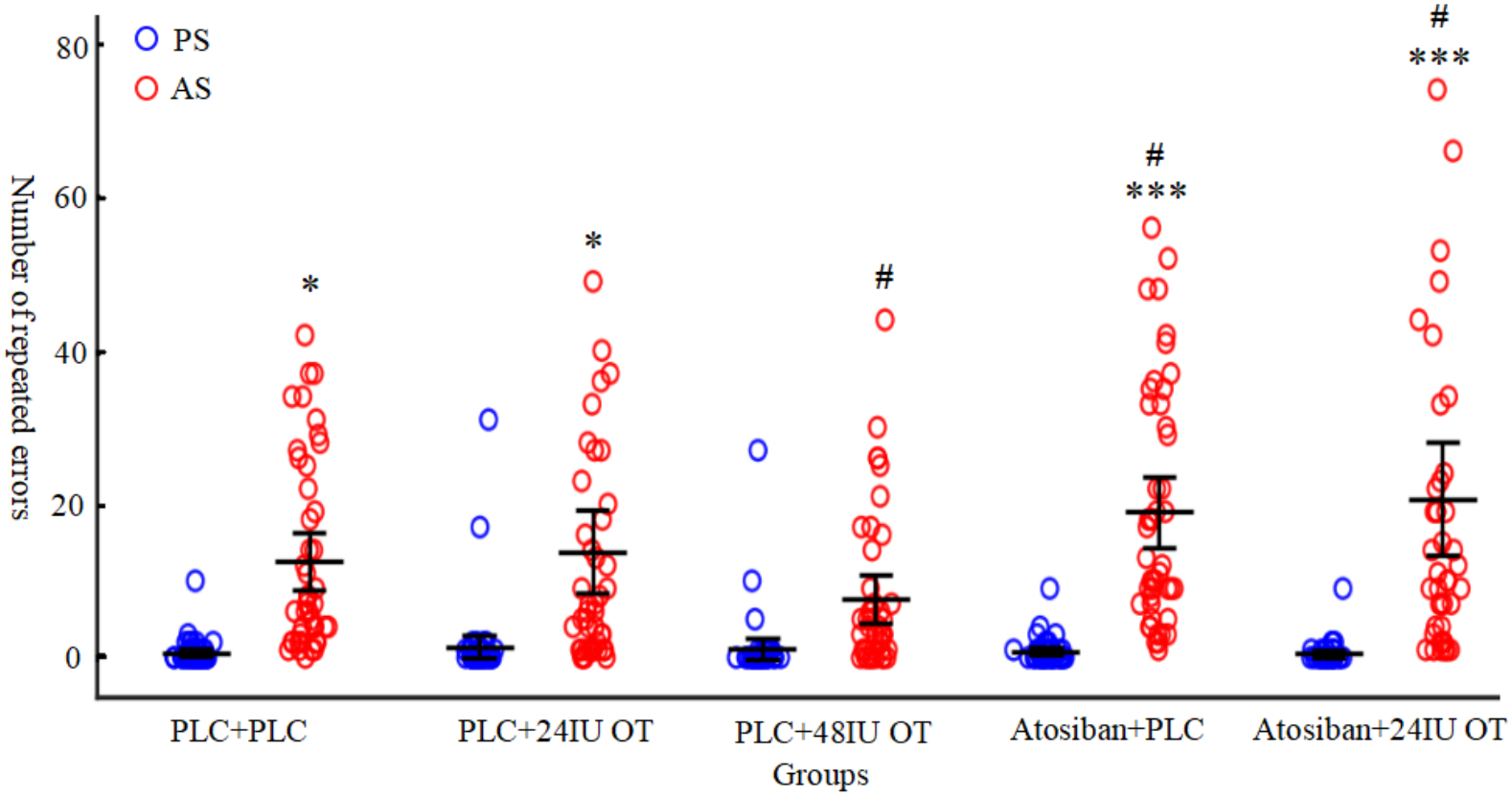
Treatment effect on mean numbers of repeated errors in prosaccades (PS) and antisaccades (AS) across groups. \**p* < 0.05, *** *p* < 0.001 compared to the same task in the PLC + 48IU OT group. **#** *p* < 0.05 compared to the same task in the PLC + PLC group. Bars indicate means and 95% confidence intervals.

### Comparisons of the ratio of AS error rate to PS latency across groups

For the ration of AS error rate to PS latency Welch’s ANOVA showed that there was a significant effect of group (*F*_(4,218)_ = 6.593, *p* < 0.001, □ _*p*_^*2*^ = 0.108). Post hoc tests (Tukey’s HSD) showed that the ratio in the PLC+ 48IU OT group was significantly smaller than that in any other group (vs. PLC + PLC: *p* = 0.011, Cohen’*d* = 0.423; vs. PLC + 24IU OT : *p* = 0.027, *d* = 0.422; vs. atosiban + PLC: *p* < 0.001, *d* = 0.893; vs. atosiban + 24IU OT: *p* < 0.001, *d* = 0.863). The PLC + PLC group was significantly smaller than atosiban + PLC ( *p* = 0.015, *d* = 0.471), and atosiban + 24IU OT groups (*p* = 0.041, *d* = 0.440) and the PLC + 24IU OT group was significantly smaller that atosiban + PLC group ( *p* = 0.026, *d* = 0.472), and marginally smaller than atosiban + 24IU OT group (*p* = 0.060, *d* = 0.441) (See Figure 5 for details).

**Figure 5.**
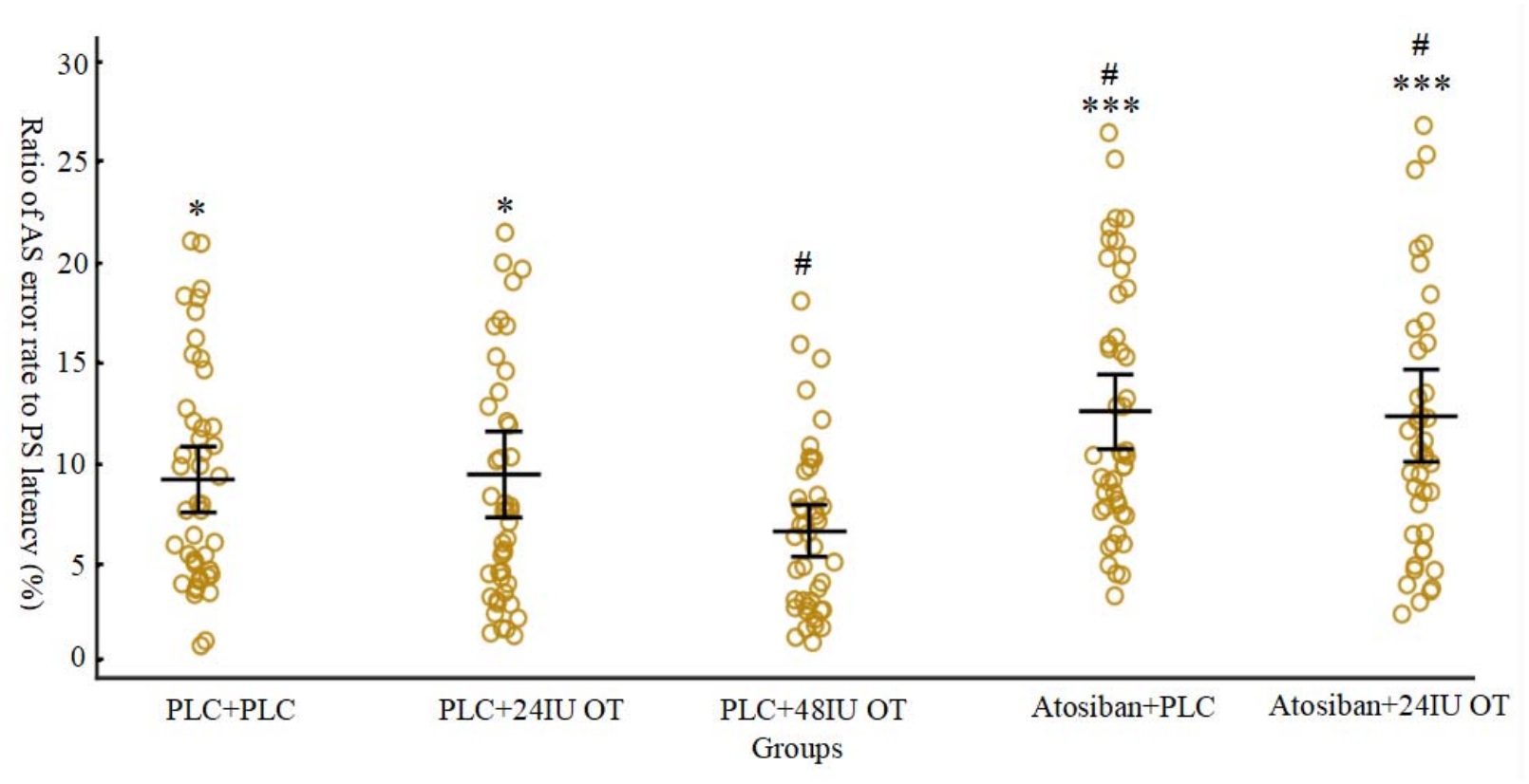
Treatment effect on the mean of antisaccade (AS) error rate divided by prosaccade (PS) latency across groups. \**p* < 0.05, *** *p* < 0.001 compared to the PLC + 48IU OT group. **#***p* < 0.05 compared to the PLC + PLC group. Bars indicate means and 95% confidence intervals.

When face emotional valence was also added as a factor, results showed that there was a significant effect of group (*F*_(4,218)_ = 6.593, *p* < 0.001, □ _*p*_^*2*^ = 0.108), but no significant main effect of valence (*F*_(4,215)_ = 2.168, *p* = 0.071, □_*p*_^*2*^ = 0.010) or an interaction effect of group × valence (*F* _(16,872)_ = 0.464, *p* = 0.963, □_*p*_^*2*^ = 0.008), indicating that the treatment effect was not significantly modulated by emotional valence.

### Comparisons of absolute increases in OT concentrations across groups

A two-way mixed ANOVA was performed to examine absolute increases in OT concentrations at T2 and T3 among different groups. Samples were successfully analyzed at the different time points in 209 subjects Results revealed significant main effects of time (*F*_(1,204)_ = 42.928, *p* < 0.001, □_*p*_^*2*^ = 0.174) and group (*F*_(4,204)_ = 8.524, *p* < 0.001, □_*p*_^*2*^ = 0.143), as well as a group × time interaction effect (*F*_(4,204)_ = 13.978, *p* < 0.001, □ _*p*_^*2*^ = 0.215). Post hoc tests for the interaction indicated no significant between-group differences at T2 (*F*_(4,204)_ = 1.103, *p* = 0.356, □_*p*_^*2*^ = 0.021) whereas at T3 (*F*_(4,204)_ = 13.439, *p* < 0.001, □_*p*_^*2*^ = 0.209). Post hoc tests (Tukey’s HSD) showed that the PLC + 48IU OT group (+ 6.66 pg/ml) had significantly greater increases in concentrations relative to the PLC + PLC (+ 0.06 pg/ml, *p* < 0.001, Cohen’*d* = 2.406), PLC + 24 IU OT (+ 3.55 pg/ml, *p* = 0.012, *d* = 1.135), atosiban + PLC group (-0.30 pg/ml, *p* < 0.001, *d* = 2.539) and atosiban + 24 IU OT (+ 3.70 pg/ml, *p* = 0.028, *d* = 1.078) groups. Similarly, both the PLC + 24IU OT and atosiban + 24IU OT groups exhibited significantly greater increases in OT concentrations than the PLC + PLC group (*p* = 0.001, *d* = 1.271; *p* = 0.003, *d* = 1.328). See Figure S1 for details.

### Associations between behavioral indicators and absolute changed concentrations of OT at T3

There were no significant associations between absolute changes in plasma OT concentrations at T3 and any eye-tracking measured within the five treatment groups (all *ps* > 0.15). However across all treatment groups, absolute changes in OT were significantly negatively associated with AS error rate (*r* = -0.205, *p* = 0.005), the ratio of AS error rate to PS latency (*r* = -0.195, *p* = 0.008), and AS repeated errors (*r* = -0.183, *p* = 0.013), but not with PS error rate (*r* = -0.040, *p* = 0.592), latency (PS: *r* = 0.039, *p* = 0.597; AS: *r* = -0.013, *p* = 0.864) or PS repeated errors (*r* = 0.009, *p* = 0.900).

## Discussion

The main objectives of the current study were to determine whether either exogenous administration of OT or antagonism of its peripheral receptors using an oromucosal route significantly influenced either top-down or bottom-up attention and/or the balance between the two using a demanding version of the well-known AS task. Results showed that compared to PLC, OT dose-dependently increased plasma OT concentrations, but only 48IU OT significantly increased PS latencies and reduced AS error rate, repeated errors, and the ratio of AS error rate to PS latency, while atosiban had the opposite effect. Giving the lower dose of OT (24IU) did not prevent atosiban from having this effect. Overall, this suggests that when task demands in the AS paradigm are higher, OT acts to facilitate rather than interfere with top-down attention, as well as influencing the balance between top-down and bottom-up attention and facilitating learning from errors. Given that oromucosal administration of both OT and atosiban are likely to primarily only target peripheral OT receptors, this also further supports the importance of both peripheral exogenous and endogenous OT concentrations for influencing behavior, presumably via acting on receptors activating vagal projections to the brain.

### OT facilitates top-down attention when task demands are greater

As we predicted, a key difference between the findings in our current study and those from three previous studies using a less demanding AS paradigm (Xu X et al., 2019; Xu D et al., 2022; Zhuang et al., 2022) was that OT significantly decreased rather than increased AS errors indicating a facilitation rather than a weakening of top-down attention control, although this only occurred with the higher dose of 48IU. This was paralleled by the receptor antagonist atosiban significantly increasing AS errors. This finding that OT can enhance top-down control is supported by a recent EEG using cue-target visual search and face distractor interference tasks (Zhou et al, 2026). The implication of this finding is that OT can both interfere with and strengthen top-down attention depending upon task demands. In the less-demanding version of the AS paradigm, it seems likely that because task difficulty is low, OT treatment promotes greater attention to responding quickly rather than accurately, and this focus on speed tends to make performance more susceptible to interference from bottom-up attention to salient social stimuli. On the other hand, when task difficulty increases, OT promotes greater focus on accuracy in the AS condition by facilitating top-down attention and weakening potential interference effects via bottom-up attention. This conclusion is supported by the finding that the ratio of AS error rate to PS latency is significantly decreased as a result of both the decrease in AS errors and a corresponding increase in PS latencies. The increase in PS latencies may indicate a reduction in impulsive responding to salient stimuli influenced by bottom-up attention mechanisms based on the competitive model (Cutsuridis, et al., 2014; Cutsuridis, 2015; Cutsuridis, 2017; Cutsuridis, et al., 2021). Overall therefore, when task demands are high, OT may act to influence the balance of top-down versus bottom-up attention primarily to help the effectiveness of top-down attention mechanisms. On the other hand, when task demands are low, OT preferentially promotes a more rapid detection of salient stimuli via bottom-up mechanisms which can in turn interfere with a task requirement to ignore them.

In contrast to previous studies investigating the effects of 24IU OT on performance in an easier version of the AS task, we found no evidence that OT reduced post-task state anxiety scores although there was a significant post-task reduction in scores across all groups, possibly reflecting reduced anxiety once the demanding task was completed. In previous studies, state anxiety was also measured post-task but was only reduced following OT and not PLC treatment (Xu X et al., 2019; Xu D et al., 2022), possibly indicating that there was no task-related anxiolytic component.

### Dose-dependent effects of OT

Originally, we had expected to observe a significant effect on performance in the AS task with both the lower and higher doses of OT, given that a significant treatment effect was found in our previous studies with oromucosal administration of the 24IU dose using the less demanding AS task (Xu D et al., 2022; Zhuang et al., 2022). We also only used the lower dose in conjunction with atosiban in consideration of the competitive antagonist being more likely to produce an effect on blocking the effects of a lower OT dose. Instead, in line with findings in a parallel study we conducted on preference for social vs non-social stimuli (Zhang et al., 2026), we found that the lower dose of OT had no effect compared to PLC, or to the higher OT dose, and did not prevent antagonist effects of atosiban. Both the 24IU and 48IU doses significantly increased plasma OT concentrations by 30 minutes post-administration although the 48IU dose produced an increase of nearly twice that of the 24IU dose (6.66 vs 3.55 pg/ml). The time to maximum (Tmax) plasma concentration for an oromucosal OT dose of 24IU is around 34 minutes which is close to our chosen sampling time and concentrations remain increased in blood for another 30-45 minutes (Kou et al., 2021; Xu D et al., 2024). One possibility is that the effects of OT on enhancing the salience of social or other stimuli via facilitating bottom-up attention, as found in our previous studies (Xu X et al., 2019; Xu D et al., 2022; Zhuang et al., 2022), may be more sensitive than those primarily facilitating top-down attention mechanisms. Thus, while 24IU may be sufficient to promote interference with top-down attention by increasing the influence of bottom-up attention in the context of an easier AS task, it could require a higher dose to directly facilitate top-down attention in more demanding task contexts. There is some evidence that effects of intranasal OT on brain and behavior can be dose dependent (Quintana et al., 2017; Chen et al., 2021) and subcortically located mechanisms underlying bottom-up attention are generally less complex than the more distributed ones underlying top-down attention (Katsuki and Constantinidis, 2014) and may respond differently to pharmacological interventions (Noudoost and Moore, 2011). Clearly in future experiments it will be important to investigate whether atosiban can block attentional effects of a higher dose of OT.

In agreement with our previous study (Zhang et al., 2026), and a study in rodents (Babic et al., 2015), we found that atosiban did not significantly alter blood OT concentrations, and that although blood concentrations rose significantly to a mean of 3.7 pg/ml when 24IU OT was given after atosiban, there was still evidence of impaired top-down attention.

While we did not find evidence for significant within group correlations between absolute changes in OT 30 minutes after it was administered and any of the eye-tracking measures we took, although there was a significant negative correlation across groups for AS errors, AS repeated errors, and the ratio of AS errors to PS latencies, perhaps indicating a consistent but complex interaction between changes in OT concentrations and top-down attention measures in the AS task. There was also no significant correlation between changes in OT concentrations in a group receiving OT and AS errors in a previous study using oromucosal administration where top-down attention was reduced (Xu D et al., 2022). This contrasts with some other studies with different paradigms where a significant association was found in groups receiving exogenous OT administration (Chen et al., 2022; Zhang et al., 2026).

### Potential mechanisms of OT modulation of top-down attention

The current findings support previous studies reporting that both intranasal and oromucosal administration of OT may produce functional effects primarily via peripheral receptors in the heart and gastrointestinal systems stimulating vagal inputs to the brainstem and subsequently influencing multiple areas of the brain controlling social behavior and pituitary hormone release (Yao and Kendrick, 2025; Zhang, et al 2026) in line with Porges polyvagal theory (Porges, 2021). OT is known to influence functional connectivity and integration of the dorsal attention system associated with top-down attention (Jiang et al., 2021; Xin et al., 2021) although this has yet to be established in the context of its effects observed here in the AS task. In terms of associated cognitive processing, individuals in the 48=IU OT group made significantly fewer repeated errors, whereas those in atosiban groups showed significantly more, suggesting a role for OT in influencing top-down, metacognitive and post-error adjustment abilities. Both metacognition and post-error adjustment are associated with anterior cingulate cortex and prefrontal cortex, and OT has also been shown to modulate functional connectivity in these regions (Janz, et al., 2023; Liu, et al., 2023; Xie, et al., 2025).

In terms of the receptor mechanisms involved, OT is able to target the 7-transmembrane G protein-coupled OT receptor by binding to either G(i) or G(q) proteins (Jurek and Neumann, 2018). Atosiban acts as a competitive antagonist at OT receptor G(q) coupling and a partial agonist at G(i) coupling associated with anxiolytic effects (Reversi, et al., 2005; Busnelli, et al., 2012). Thus, our findings overall suggest that exogenous administration of 48IU OT facilitates top-down control and that atosiban prevents effects of endogenous OT by acting mainly on G(q) coupled receptors in the current version of the AS task.

Although both OT and atosiban can also bind to vasopressin V1a and V2 receptors, it is unlikely that this is the mechanism in the current study. Firstly, OT has a much lower affinity for vasopressin receptors (Ślusarz et al., 2004), and secondly, an equimolar dose of intranasal vasopressin had the same effect on interfering with top-down attention in the simpler version of the AS task as OT (Zhuang, et al., 2021), suggesting that the two peptides can affect performance in this task by acting independently on their own receptors. Whether oromucosal vasopressin can also facilitate top-down attention at higher doses in the more demanding version of the AS task remains to be investigated.

## Limitations

There are several limitations in our current study. Firstly, only male subjects were recruited in line with previous experiments using the AS task. There is some evidence for sex-dependent effects of OT on neural and cognitive processes (Gao et al., 2016; Luo et al., 2017) and so it is possible that attentional effects of OT may be influenced by gender. Secondly, we did not test whether OT can have the opposite effects on AS errors under a less demanding version of the AS task although the consistent findings from three previous studies (Xu X et al., 2019; Xu D et al., 2022; Zhuang et al., 2022) provide robust evidence. Finally, while we presume that both OT and atosiban, when administered oromucosally, are likely only to influence peripheral receptors, we cannot completely exclude the possibility that some of these substances might also directly enter the brain.

## Data Availability

All data produced in the present study are available upon reasonable request to the authors

## Funding

Funding for this study was provided by Sichuan Province Key Research and Development Project [grant number 2023YFWZ0003]. The grant awarding body played no further role in study design; in the collection, analysis and interpretation of data; in the writing of the report; and in the decision to submit the paper for publication.

## Competing interest

The authors declare no competing interests.

## Author Contributions

KMK and YZ designed the study; YZ, PL, LL and KY conducted the experiment and collected the data; HL completed the ELISA analysis; XW completed the treatment distribution during the double blind process; YW provided technical assistance and supervision; YZ and KMK performed the data analysis; YZ wrote the manuscript draft and KMK critically revised the manuscript and all authors approved the final draft.

---

**Table 1:** Ages and questionnaire scores of participants across groups.

|  | PLC+PLC (N=45) | PLC+24IUOT (N=46) | PLC+48IU OT (N=46) | atosiban+PLC(N=43) | atosiban+24IU OT(N=43) | *F (p)* |
|---|---|---|---|---|---|---|
| Age(yrs) | 21.82±1.90 | 21.09±2.39 | 21.21±2.30 | 20.65±2.01 | 20.91±2.37 | 1.781 (0.134) |
| AQ | 21.27±5.96 | 21.50±6.13 | 22.33±5.44 | 22.42±5.81 | 21.42±5.85 | 0.383 (0.820) |
| STAI-T | 41.24±8.24 | 44.00±7.47 | 43.88±7.53 | 42.16±8.67 | 42.98±7.95 | 0.961 (0.430) |
| BDI | 6.18±7.56 | 8.48±8.90 | 6.86±6.93 | 6.89±7.72 | 6.53±6.49 | 0.615 (0.652) |
| LSAS |  |  |  |  |  |  |
| anxiety | 15.67±12.10 | 22.13±14.93 | 19.88±13.11 | 17.36±11.82 | 19.86±12.59 | 1.691 (0.153) |
| avoidance | 15.24±12.81 | 20.20±13.73 | 18.33±13.22 | 14.98±12.47 | 17.33±12.77 | 1.274 (0.281) |
| BIS | 19.37±3.02 | 19.59±2.89 | 19.00±2.90 | 19.73±3.11 | 19.63±2.93 | 0.429 (0.788) |
| BAS | 39.79±4.13 | 39.41±3.77 | 39.02±4.06 | 40.10±3.87 | 40.10±3.81 | 1.090 (0.363) |
| state-STAI |  |  |  |  |  | group:0.87(0.49); group×time:1.87 (0.49); time:27.12(<0.001) |
| pre | 36.47±8.26 | 39.61±7.51 | 38.58±7.57 | 38.02±7.14 | 37.58±6.82 |  |
| post | 32.86±6.74 | 38.04±7.41 | 36.66±7.44 | 36.52±9.75 | 34.79±8.11 |  |
| PANAS-P |  |  |  |  |  | group:0.73(0.57); group×time:0.45 (0.77); time:6.51 (0.011) |
| pre | 25.61±6.38 | 24.57±6.71 | 24.60±6.99 | 25.33±6.37 | 25.84±7.55 |  |
| post | 24.41±8.08 | 23.24±6.71 | 22.73±7.19 | 24.74±8.03 | 25.56±7.19 |  |
| PANAS-N |  |  |  |  |  | group:1.46(0.22); group×time:1.32 (0.26); time:17.25(<0.001) |
| pre | 13.05±4.07 | 14.89±5.95 | 14.75±6.37 | 14.04±5.08 | 14.27±5.63 |  |
| post | 11.05±3.54 | 13.89±5.85 | 12.33±4.59 | 13.78±6.51 | 13.09±6.14 |  |

The table shows mean ± SEM age and questionnaire scores for subjects in the 5 treatment groups together with *F* and *p* values for group differences. State-STAI, PANAS-P and N show scores before and after treatment and the antisaccade task with group × time statistics.

## Notes

### Competing Interest Statement

The authors have declared no competing interest.

### Clinical Trial

NCT07140237

