## Supplementary Material for "Opposing modulation of top-down attention control by oromucosal oxytocin and atosiban in an antisaccade task"

**Supplementary Material 1: Drug application and administration method**

Solutions were prepared every 3 days during data collection, stored in 5 ml sterilized nasal spray bottles (0.1 ml per spray) at 4˚C to maintain efficacy.

1. 24IUOT solution: OT powder (oxytocin acetate – synthetic, supplied by Sichuan Defeng, Pharmaceutical Company, Chengdu, China) was diluted in a solution of 0.9% sodium chloride and glycerol, at 4 IU per spray.

2. 48IUOT solution: OT powder (oxytocin acetate – synthetic, supplied by Sichuan Defeng Pharmaceutical Company, Chengdu, China) was diluted in a solution of 0.9% sodium chloride and glycerol, at 8 IU per spray.

3. Atosiban solution: Atosiban powder (atosiban acetate – synthetic, Sigma-Aldrich, St. Louis, MO, USA) was diluted in a solution of 0.9% sodium chloride and glycerol, at 25ug per spray. The 150μg atosiban dose (25μg per spray) was chosen because: ⅰ) 60μg intranasal atosiban significantly affects time perception and the ability of discriminate steroid components of male and female odors (Liu, et al., 2018; Chen, et al., 2021; ⅱ) oromucosal administration results in lower peripheral OT concentrations than intranasal (Xu, et al., 2022).

4. Placebo solution: Its ingredients included 0.9% sodium chloride and glycerol.

For double-blinding, another student covered all bottles with identical sticky notes labeled 1 or 2 (1 = first administration, 2 = second). Participants sprayed six times, alternating on and under the tongue.

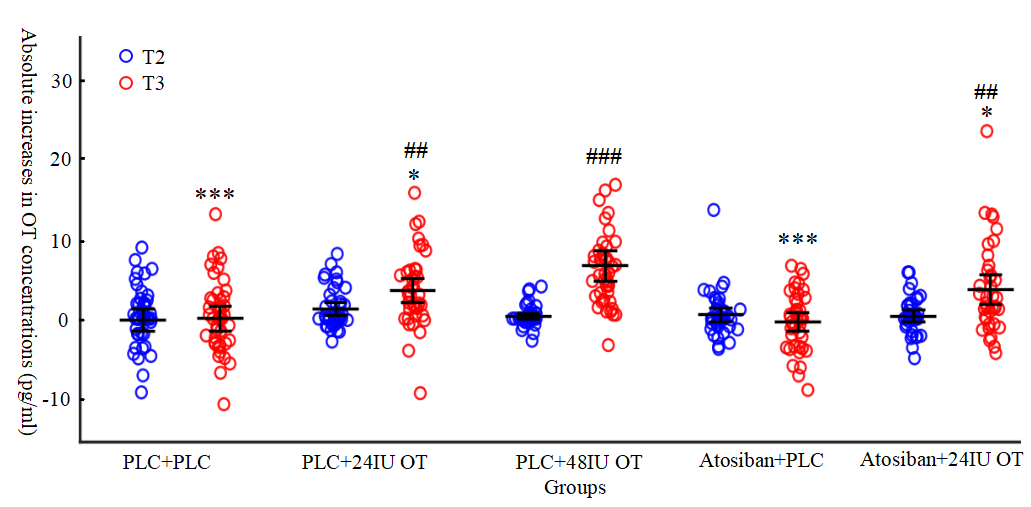
**Figure S1:** Absolute increases in OT concentrations across groups at +15 (T2) and +45 (T3) min time points compared to time 0 (T1). **p* < 0.05, *** *p* < 0.001 compared to the PLC + 48IU OT group. ## *p* < 0.01 compared to the PLC +PLC group. Bars indicate means and 95% confidence intervals.
